# Ancestry-aware GWAS and functional annotation implicates novel Acute Lymphoblastic Leukemia risk genes

**DOI:** 10.64898/2026.12.08.26369989

**Authors:** Jalen Langie, Yunqi Li, Zixuan Eleanor Zhang, Wenjian Yang, Alice Y. Kang, Libby Morimoto, Daniel O. Stram, Nicholas Mancuso, Xiaomei Ma, Catherine Metayer, Michael E. Scheurer, Jun J. Yang, Joseph L. Wiemels, Steven Gazal, Adam J. de Smith, Charleston W.K. Chiang

**Affiliations:** Center for Genetic Epidemiology, Department of Population and Public Health Sciences, University of Southern California Keck School of Medicine, Los Angeles, CA, USA; USC Norris Comprehensive Cancer Center, University of Southern California, Los Angeles, CA, USA; Department of Pediatrics, Beckman Research Institute, City of Hope, Duarte, CA, USA; Department of Population Sciences, Beckman Research Institute, City of Hope, Duarte, CA, USA; Department of Genetics, Perelman School of Medicine, University of Pennsylvania, Philadelphia, PA, USA; Department of Biostatistics, Epidemiology and Informatics, Perelman School of Medicine, University of Pennsylvania, Philadelphia, PA, USA; Center for Computational Biomedicine, Perelman School of Medicine, University of Pennsylvania, Philadelphia, PA, USA; Department of Pharmacy and Pharmaceutical Sciences, St. Jude Children’s Research Hospital, Memphis, Tennessee, USA; School of Public Health, University of California Berkeley, Berkeley, CA, USA; Department of Population and Public Health Sciences, University of Southern California Keck School of Medicine, Los Angeles, CA, USA; Department of Quantitative and Computational Biology, University of Southern California, Los Angeles, CA, USA; Department of Chronic Disease Epidemiology, Yale School of Public Health, New Haven, CT, USA., Department of Pediatrics, Emory University School of Medicine, Atlanta, GA, USA; Aflac Cancer & Blood Disorders Center, Children’s Healthcare of Atlanta, Atlanta, GA, USA

## Abstract

Previous studies have identified associations between local Indigenous American (IA)-like ancestries and acute lymphoblastic leukemia (ALL) risk. With this in mind, we leveraged the largest-to-date compilation of Latino ALL datasets (3,813 cases, 12,759 controls) and applied two complementary ancestry-aware methods, *Tractor* and the ancestry-genotype intersection of union test (*IUT*), to identify additional regions of the genome that might be associated with ALL. When comparing the methods, we found that previously identified ALL risk variants were more amenable to discovery via standard GWAS, though there were some loci at which *Tractor* or the *IUT* showcased increased statistical power. Our genome-wide analysis identified potentially novel signals at chr2q21.3, chr3p24.2, chr14q23.3, chr15q22.31, and chr22q12.1, among which chr3p24.2 and chr14q23.3 replicated in an additional multi-ancestry panel of 65,774 (1588 cases, 64186 controls) individuals. We then performed statistical fine-mapping followed by a combination of gene-prioritization strategies, which incorporated colocalization with single cell expression trait loci and an ensemble SNP-to-gene map. These results highlight established ALL risk genes (e.g., *IKFZ1*, *ARID5B*), but also putatively novel ones such as *XBP1* and *TOP2B* that could inform future functional validation studies. Our study illustrates the importance of including diverse samples in genomic studies and leveraging statistical tests that incorporate genetic ancestries to identify causal risk genes that are relevant to all human populations.

## Introduction

Acute lymphoblastic leukemia (ALL) is a complex disease driven by multiple genetic and environmental factors. Genome-wide association studies (GWAS) have identified over 20 risk loci associated with ALL, typically located in or near genes with functions relating to immune regulation, lymphopoiesis, or oncogenesis ^1^. Based on estimates from European ancestry cohorts, the SNP heritability of ALL has been approximated between 18% and 21% in European American populations ^2–4^. While these estimates strongly support the genetic etiology of ALL, across multi-ethnic populations, known ALL risk loci only account for a fraction of familial relative risk ^2^. Together, these findings may suggest that additional loci have yet to be uncovered.

While understanding the genetic etiology and architecture of ALL is clearly underway ^5,6^, much less attention has been given to the cross-ancestry architecture of the disease. Cross-ancestry genetic architecture, often referring to allele frequencies across populations or heterogeneity of effect by local ancestry, can be investigated through leveraging admixed populations ^7^. Latino individuals, whose genetic lineage derives from Indigenous American (IA)-, European-, and African-like sources ^8^, display an increased risk for ALL compared to their non-Latino counterparts^9^. While some of these differences in risks are likely driven by environmental factors^10,11^, it has been demonstrated that haplotypes derived from IA-like ancestries harbor ALL risk alleles more often than haplotypes of other ancestral origins^12^ – suggesting that risk alleles are more frequent in IA-like ancestries. Risk alleles may also exert different effects depending on the local ancestral background, though studies have been inconclusive, with some analyses reporting stronger allelic effect size on IA-like haplotypes at some loci^13^ or with increasing overall IA ancestry ^14^ and others finding little evidence of ancestry-allele interaction^12^. Regardless, through specialized methods, ancestry signals and gene-local ancestry interaction (GxLA), if present, can be leveraged to identify genetic risk loci relevant to all populations.

Novel approaches that leverage ancestry information in understudied, admixed populations have been proposed ^15–17^. One such method, *Tractor* ^15^, models GxLA by tracking risk alleles originating from each ancestral background. As a result, *Tractor* can showcase improved power over standard GWAS, but loses power when GxLA is absent ^15^ or when allele frequencies differ substantially between parent populations ^7^. Another method, the *Intersection of Union Test (IUT)* for ancestry and genotype associations ^17^, evaluates the composite hypothesis that, at a given locus, there is both a genotype and ancestry association. Unlike previous ancestry aware methods, the *IUT* is able to account for the direction of the ancestry effect and detect regions of the genome that display strong ancestry associations with the phenotype. However, compared to GWAS, the approach loses power when the effects of ancestry and genotype are in opposite directions or when ancestry specific effects are absent^17^. Due to these tests’ specific features, each model can be exploited to explore the overall and cross-ancestry architecture of traits within admixed populations and localize variants that may be missed by conventional methods.

Building on prior analyses that demonstrate the positive association between local IA-like ancestry and ALL risk ^12^, in the present study we apply *Tractor* ^15^ and *IUT* ^17^ to uncover new loci associated with ALL. We applied these methods to the largest Latino ALL cohort to date, comprising 3,813 ALL cases and 12,759 controls across four studies. Next, we performed multi-population fine-mapping of known and potentially novel ALL risk regions. Finally, we used fine-mapped variants for SNP-to-gene mapping and prioritization, in order to nominate putative causal genes functionally relevant to ALL.

## Methods

### Cohorts and Subjects

Genotype information was obtained from multi-ethnic participants (Latino, Non-Latino Black, Non-Latino East Asian, Non-Latino White) across various studies. Data from self-reported Latino study participants were from the California Cancer Research Linkage Project (CCRLP), the Kaiser Resource for Genetic Epidemiology Research on Aging Cohort (Kaiser-GERA), California Childhood Leukemia Study (CCLS), Children’s Oncology Group (COG), Multi-Ethnic Study of Atherosclerosis (MESA), the Adolescent and Childhood Cancer Epidemiology and Susceptibility Service for Texas and Reducing Ethnic Disparities in Acute Leukemia (ACCESS/REDIAL) ^18^ and the Hispanic Community Health Study/Study of Latinos (HCHS/SOL) ^19^. As done in prior studies ^20,21^ the CCRLP, comprised of both cases and controls, was combined with controls from Kaiser-GERA. Cases from COG were paired with controls from MESA; cases from ACCESS/REDIAL were merged with controls from HCHS/SOL, as previously described ^12^. Data from individuals who self-reported as Non-Latino Black, Non-Latino East Asian, and Non-Latino White were obtained from CCRLP (cases and controls) and Kaiser-GERA (controls). SNP array data quality control was performed as previously described ^12^, with the addition of removing PCA outliers defined as individuals whose respective PC values (first 20) were greater or less than 10 standard deviations from the mean of each corresponding PC. Genotype imputation was performed using the TopMed Imputation Server and reference panel ^22^. The sample size and number of SNPs after quality control per combined cohort are shown in **Supplementary Table 1.** This study was approved by the institutional review boards of the California Health and Human Services Agency, University of Southern California, Children’s Oncology Group, Baylor College of Medicine, Yale University, and University of California, Berkeley.

### Local Ancestry Inference

Local ancestry inference was carried out using *RFMIX* ^23^ and reference haplotypes of known Indigenous-American, African, and European-like ancestries, as previously described ^12,24^. Because local ancestry inference is probabilistic and often collapses highly diverse populations into large continental superpopulations (e.g. “Non-Finnish European”, “Indigenous American”, etc), we have appended suffix “-like” to ancestry descriptors after they have been assigned by *RFMIX* (e.g “European-like”, “Indigenous-like”) to remind the reader of this uncertainty ^25^.

### Ancestry-Aware GWAS Methods

A summary of our analysis scheme can be found in **Supplementary Figure 1**. We applied ancestry-aware gene mapping methods, *Tractor* ^15^ and a genotype-ancestry Intersection of Union Test (*IUT*) ^17^, to our Latino cohorts. The *Tractor* model, and methods similar to it ^26^, allow genotype effects to differ by ancestry. This is accomplished by regressing phenotype on genotype, but re-parameterizing genotype such that it is divided into separate ancestry effects. Genotype is decomposed into 2 or more variables corresponding to the number of risk alleles originating from each ancestral background. Here, we apply the method to Latinos (three-way admixed). Adapted from the *Tractor* flagship paper ^15^, the three-way *Tractor* model is as follows:

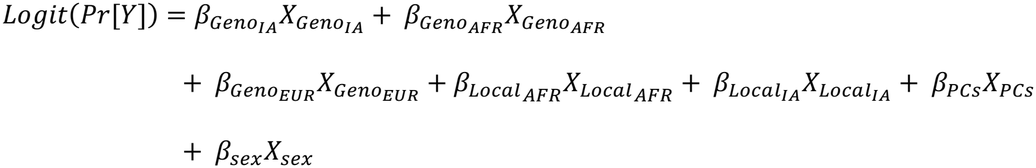

Here, *β_Geno_IA__X_Geno_IA__*, *β_Geno_AFR__X_Geno_AFR__*, and *β_Geno_EUR__X_Geno_EUR__* respectively represent the effects and dosages of risk alleles originating from the Indigenous American, African, and European-like haplotypes, *β_Local_AFR__X_Local_AFR__* and *β_Local_IA__X_Local_IA__* represent the effects and dosages of African and Indigenous American-like local ancestry, and *β_PCs_X_PCs_* and *β_sex_X_sex_* represent the effects and values of the covariates: principal components and sex. This model evaluates whether the ancestry specific beta is significantly different than 0 for each variant. Consequently, ancestry specific summary statistics for Indigenous American, European, and African-like ancestry components are generated. As designed, compared to standard GWAS, Tractor exhibits the most substantial power gains when effect size differs across ancestries (ref^15^). However, the additional degree of freedom and re-parameterization of the genotype variable can cause the test to be sensitive to various genetic architectures and lose power in the absence of GxLA ^7,16^. The Tractor test statistic was recorded in two ways: (1) By using the lowest p-value across ancestry specific summary statistics and (2) via a Likelihood Ratio Test (LRT). The LRT was performed by comparing the full model (all variables, including risk alleles) to the null model (only local ancestry, principal components, and sex).

The *IUT*^17^ is a joint ancestry-genotype association test. It requires local ancestry-stratified association testing, admixture mapping summary statistics, and allele frequency information as input. For each SNP being tested, stratified association testing was conducted by stratifying individuals according to Indigenous-like local ancestry dosage (0,1, or 2 copies) and performing genotype association testing within each stratum. Strata were identified using Tractor ancestry deconvoluted VCF files. In each strata, ALL case-control status was regressed on genotype, the first 20 PCs, and sex using PLINK v2 ^27^. Admixture mapping was performed by regressing ALL case-control status on IA-like ancestry dosage with global African-like and European-like ancestries and PCs as covariates, as described previously ^12^. The Z score for the *IUT* is defined below, where f_2_ is the allele frequency of the variant in the highest local ancestry strata, f_0_ is the allele frequency of the variant in the lowest local ancestry strata, Z_AM_ is the Z-score from admixture mapping, and Z_geno_ is the Z score from stratified association testing.

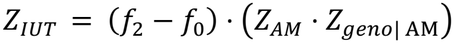

Because the Z_IUT_ is the product of two Z scores, it is not normally distributed ^17^. As a result, we calculated p-value using the *RMediation* package in R^28^, which assumes a product normal distribution. *IUT* aims to combine the ancestry association signal with the genotypic association signal independent of ancestry; consequently, the test will lose power if the ancestry signal is not substantial or if the ancestry and genotype signals are in opposite directions ^17^.

The ancestry-aware methods were applied genome-wide in each of our Latino case-control cohorts. The cohorts were then meta-analyzed using *METAL*^29^ and genomic control was taken to account for inflation in each *Tractor* and *IUT* analysis, prior to meta-analysis.

### Power comparisons between tests

Both *Tractor* and the *IUT* were applied to known ALL risk loci and the power of each method was compared to standard GWAS. Standard GWAS was performed by regressing ALL case-control status on variant genotype, the first 20 PCs, and sex. Power relative to standard GWAS was evaluated in terms of effective sample size using Chi-Squared values of each test, following the equation from Campos et al., (2023) ^30^.

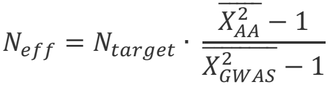

Here, 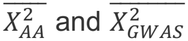 represent the average Chi-Squared test statistic for the ancestry aware methods (Tractor, IUT) and GWAS, respectively. *N_target_* is sample size. The different models have different degrees of freedom, and thus the chi-squared statistics cannot be compared directly. We converted the p-value back to an equivalent chi-squared statistic with degrees-of-freedom = 1 and then use the average across loci in the equation above to calculate effective sample size.

### Multi-population replication

We conducted a multi-ethnic replication analysis using individuals who self-reported as Non-Latino Black (N = 2191), Non-Latino East Asian (N = 5306), and Non-Latino White (N = 58277) American, from the combined CCRLP/Kaiser-GERA cohort. Quality control was performed as described in the Latino only analysis. We tested all putatively novel variants with P < 1 x 10^-7^ from the Latino-only *Tractor* and *IUT* analyses. Our test was one-sided, as we evaluated the hypothesis that the effect of the allele in the replication analysis was in the same direction of that of the discovery.

### Multi-population Fine-Mapping

Multi-population fine-mapping has been shown to improve the efficacy and resolution of fine-mapping ^31^, particularly when populations from multiple ancestries are included and the differences in linkage disequilibrium between ancestries are leveraged. When admixed populations such as Latinos are included in multi-population fine-mapping, recent literature has suggested two contrasting approaches. In the more conventional approach, populations are incorporated into fine-mapping in units of self-reported ethnicity, as they tend to be the unit in which cohorts are recruited or genotyped. That is, Latinos or Black Americans are included with Non-Latino Whites and East Asians for fine-mapping. An alternative approach recently suggested would be to perform ancestry-deconvoluted fine-mapping (hereafter referred to as multi-ancestry fine mapping), where ancestry-specific summary statistics, such as those outputted by *Tractor*, are used as input. There is currently no consensus whether multi-ethnic or multi-ancestry fine-mapping is preferred when admixed populations are involved. Consequently, to guide our choice of fine-mapping method and statistics to use for downstream analysis, we contrasted the two approaches at known and potentially novel ALL loci using *SuShiE* ^31^. Other fine-mapping methods, such as *CARMA-X* ^32^, *MultiSuSiE* ^33^, and *MESuSiE* ^34^, were considered. *CARMA-X* ^32^, while well suited for multi-ancestry/multi-ethnic fine-mapping comparisons, is currently available for only two-way admixed populations and is not applicable here for Latinos. *MESuSiE* ^34^ is designed to differentiate between causal SNPs shared or specific across populations, but could lose power when causal variants are common across populations ^34^. *MultiSuSiE* ^33^ assumes sharing of causal SNPs across populations, a model assumption that is also made by *SuShiE* ^31^. We ultimately chose to use *SuShiE* ^31^ because it automatically determines the appropriate number of credible sets.

In addition to known ALL loci, all loci with SNPs that reached a suggestive threshold of 1 x 10^-7^ in either *Tractor* or the *IUT* were included in fine-mapping. A 1-megabase region (500 kilobases +/- the lead signal) per locus was fine-mapped. Multi-ancestry fine-mapping entailed using ancestry specific effect size estimates from *Tractor* as input. We performed multi-ancestry fine-mapping in two different ways: (1) using Latino cohorts and (2) using Latino and Non-Latino White cohorts. The first multi-ancestry fine-mapping strategy – Latino only – used all available ancestry specific summary statistics and tracts (IA, EUR, and AFR-like) from our Latino cohort meta-analysis. The second strategy supplements the data from the Latino-only strategy with Non-Latino White individuals, treating Non-Latino White study participants as a single ancestry group, though we do note that heterogeneity and structure among Non-Latino White populations has been observed ^35,36^. Multi-ethnic fine-mapping was carried out using Latino and Non-Latino White individuals, and finally a four-population version encompassing all of our available multi-ethnic cohort data including our Latino GWAS meta-analysis and three separate ALL GWAS comprising Non-Latino White, Black, and East Asian individuals from CCRLP/Kaiser.

Though mainly conducted in the context of LD-score regression ^37^, fine-mapping analyses^31,38^ also routinely use covariate-adjusted LD – in which the effects of covariates are regressed out of the genotype matrix prior to LD computation. To evaluate the potential impact of not using covariate-adjusted LD, we carried out fine-mapping using Latino meta-analysis summary statistics, used LD matrices corrected for 20 principal components and sex, and compared adjusted and unadjusted fine-mapping analyses. Single ethnic fine-mapping of Latino populations, in the context of ALL, has been previously carried out at the *IKZF1* locus^5^ and serves as a reference for the expected number of credible sets. Both covariate adjusted and unadjusted fine-mapping analyses at *IKZF1* identified 3 signals, as has been previously reported^5^. We also observed high correlation (R^2^=0.99) between the PIPs of the adjusted and unadjusted analysis across novel and potentially novel loci (**Supplementary Figure 6**). Given the highly similar results, we did not use covariate-adjusted LD for fine mapping analyses.

### SNP-to-Gene Mapping

Variants nominated to a credible set were later used for SNP-to-gene mapping and colocalization analysis. These variants were cross referenced with a combined SNP-to-gene map ^39^, which is an ensemble of 7 SNP-to-gene mapping strategies – exon data from GENCODE^40^, promoter data from Ensemble^41^, Activity by Contact (ABC), Enhancer-Promoter links from ATAC-seq data, enhancers-genes links from EpiMap^42^, fine mapped expression quantitative trait loci (eQTL) from eQTLGen ^43^, and eQTLs from Genotype Tissue Project^44^ (GTEx) to produce a weighted score. We also performed colocalization analysis using fine-mapped single cell eQTL (sc-eQTL) data of peripheral blood mononuclear cells (PBMCs) from the OneK1K cohort ^45^. Sc-eQTL summary statistics were derived by jaxQTL ^46^ within the following cell types: B lymphocytes, helper T cells (CD4 T), cytotoxic T lymphocytes (CD8 T), natural killer, Monocytes, dendritic cells, and all cells combined. We evaluated all genes within the 1 Mb region directly under the lead variant from the discovery analysis. Because the known 8q24 locus is located in a gene desert, we extended this region to included *GSDMC* and *MYC*, two genes previously associated with the locus ^21^. We performed colocalization using the *coloc* v. 6.0.1 ^47^ package in R v.4.5.1 ^28^ and its *susie-coloc* function, which allows for multiple causal signals. Our colocalization analysis evaluated the hypotheses that, in a particular fine-mapped region: (1) There no association with ALL risk or gene expression in immune cells (H_0_), (2) There is an association with ALL risk only (H_1_), (3) There is an association with gene expression only (H_2_), (4) There is an association with both ALL risk and gene-expression but it is driven by distinct causal variants (H_3_), and (5) There is an association with both ALL risk and gene expression, which is driven by the same causal variant (H_4_). The nearest gene to each of the nominated variants is also reported. All analyses were restricted to protein coding genes.

## Data availability

Genetic data from CCLS and CCRLP were procured from the California Biobank Progam (SIS request #26 and 1380). For researchers who would like to request these data, which are property of the state of California, they are required to establish a protocol with the California Department of Public Health Committee for the Protection of Human Subjects and other relevant entities – who will determine whether share of this information acceptable. The state has provided the following guidance on data sharing: “California has determined that researchers requesting the use of California Biobank biospecimens for their studies will need to seek an exemption from NIH or other granting or funder requirements regarding the uploading of study results into an external bank or repository (including into the NIH dbGaP or other bank or repository). This applies to any uploading of genomic data and/or sharing of these biospecimens or individual data derived from these biospecimens. Such activities have been determined to violate the statutory scheme at California Health and Safety Code Section 124980 (j), 124991 (b), (g), (h) and 103850 (a) and (d), which protect the confidential nature of biospecimens and individual data derived from biospecimens. Investigators may agree to share aggregate data on SNP frequency and their associated *p* values with other investigators and may upload such frequencies into repositories including the NIH dbGaP repository providing: a) the denominator from which the data is derived includes no fewer than 20,000 individuals; b) no cell count is for <5 individuals; and c) no correlations or linkage probabilities between SNPs are provided.” Data from COG and REDIAL were obtained by special request ^18,48^. Data from HCHS/SOL (phs000810.v2.p2.c1, phs000810.v2.p2.c2), MESA (phs000209.v13.p3), and COG (phs001350.v1.p1), and were obtained from dbGaP.

## Code availability

Our implementation of the IUT^17^ and workflow can be found at https://github.com/jlangie-sys/IUT-Implementation.

## Results

### Ancestry-aware mapping approaches can be more powerful than standard GWAS methods at some loci

In order to evaluate if ancestry-aware approaches could gain power in genetic mapping of a trait like ALL that shows ancestry-related effects, we compared the statistical results of *Tractor* ^15^ and the *IUT* ^17^ to standard GWAS at 27 known B-cell ALL loci. The *Tractor* statistic was calculated by testing for the effect of genotype, rather than both genotype and local ancestry, via a likelihood ratio test (Tractor-LRT) or by recording the smallest p-value across ancestry-specific summary data (Tractor-Lowest). Compared to GWAS, Tractor-LRT, Tractor-Lowest, and *IUT* exhibited a 47.55%, 31.09%, and 31.80% reduction in median effective *χ*^2^ and decreased effective sample size (**Supplementary Table 2**; **Supplementary Figure 2**).

However, at several loci, *Tractor* and/or the *IUT* are better powered than GWAS (**Supplementary Figure 3**). For instance, at the 5 loci where Tractor-Lowest outperformed GWAS (5q31.1, 10q21.3, 12q23.1, 17q21.1, and 17q21.32), *Tractor* showed a 12.38% increase in median effective *χ*^2^ relative to GWAS. Because Tractor is most suited for detecting loci that show effect size differences between ancestries ^15^, we investigated the potential role of GxLA with a Cochran’s test for heterogeneity across ancestry-specific summary statistics at known ALL loci (**Supplementary Table 3**). After Bonferroni correction (0.10/27 tests = 0.004), no locus was statistically significant for heterogeneity of effect size across ancestry groups; however, as a general pattern, the Cochran’s test statistics are larger, though non significantly (P_Kruskal-Wallis_ > 0.05), at loci where Tractor outperformed GWAS (**Supplementary Figure 4**) – consistent with presence of some GxLA for ALL and that Tractor is better suited to detect these loci.

Similarly, while the overall loss of power of the IUT test suggests that the majority of ALL loci might not be driven by ancestry signal alone, the median effective *χ*^2^ statistic of the IUT test was greater than that of standard GWAS at 12 of the 27 known ALL SNPs (2q22.3, chr5q31.1, chr6q23.3, two chr7p12.2 loci, chr9q21.31, 10p12.31, two chr10q21.3 loci, chr12q23.1, chr14q11.2, and 17q21.1; **Supplementary Table 2**), including 1 locus (chr7p12.2) that had been shown to be detectable through admixture mapping ^12^. At these loci, the median effective *χ*^2^ of *IUT* was 24.65% higher than that of GWAS (**Supplementary Table 2; Supplementary Figure 4**). This is consistent with frequencies of the risk allele being more prevalent in IA-like ancestry ^12^ and that an association testing approach incorporating effect of ancestries may have increased power.

Because our evaluation of the power of GWAS, the *IUT*, and *Tractor* was restricted to known ALL risk loci, which were first uncovered using standard GWAS, these variants have a higher likelihood of achieving maximum power in GWAS compared to non-GWAS methods – a form of “winner’s curse.” Nevertheless, because ancestry-aware mapping approaches have increased power at some of the known ALL loci, applying them genome-wide may uncover additional ALL-associated risk variants.

### Genome-Wide Scan for Novel Loci associated with ALL

We applied *Tractor* and the *IUT* genome-wide in our Latino GWAS meta-analysis to identify putative novel risk loci for ALL (**Supplementary Figure 1**; **Table 1**; **Figure 1-2)**. The IA-like ancestry-specific *Tractor* analysis (**Figure 1A**) identified known signals at chr7p12.2 (nearest gene, *IKZF1*), chr10q21.2 (*ARID5B*), chr14q11.2 (*CEBPE*), and chr21q22.2 (*ERG*), and revealed putatively novel signals at chr3q24.2 (lead variant = rs149940080, *P* = 5.51 x 10^-8^) and chr22q12.1 (lead variant = rs3514983*, P* = 5.71 x 10^-8^), respectively (**Figure 2A-B**). The EUR-like ancestry-specific *Tractor* analysis (**Figure 1B**) recapitulated known signals at chr9p21.3 (*CDKN2A/B*), chr10p12.2 (*PIP4K2A*), chr10p14 (*GATA3*), chr10q21.2 (*ARID5B*), and chr14q11.2 (*CEBPE*); no new loci were identified. The AFR-like ancestry-specific analysis (**Figure 1C**) did not reveal any significant loci; this analysis is likely underpowered as AFR-like ancestry is a minor ancestry component in our Latino cohort (estimated AFR-like ancestry = 5.91% on average ^12^). Consistent with the *Tractor* model, the potentially novel loci showcased significant GxLA, with the Cochran’s test p-value for the chr3q24.2 and chr22q12.1 loci being 4.78 x 10^-4^ and 7.09 x 10^-5^, respectively (**Table 1**). The IUT test (**Figure 1D**) recapitulated known signals at chr7p12.2 (*IKZF1*), chr10p12.31 (*BMI1*), chr10p14 (*GATA3*), chr10q21.2 (*ARID5B*), and chr14q11.2 (*CEBPE*), with potentially novel loci identified at chr2q21.3, chr14q23.3, and chr15q22.2 (**Figure 2C-E**). The lead SNPs at each locus reached p-values of 2.47 x 10^-9^(rs2289471), 1.89 x 10^-9^ (rs3216700), and 4.05 x 10^-8^ (rs142929421), respectively.

**Figure 1:**
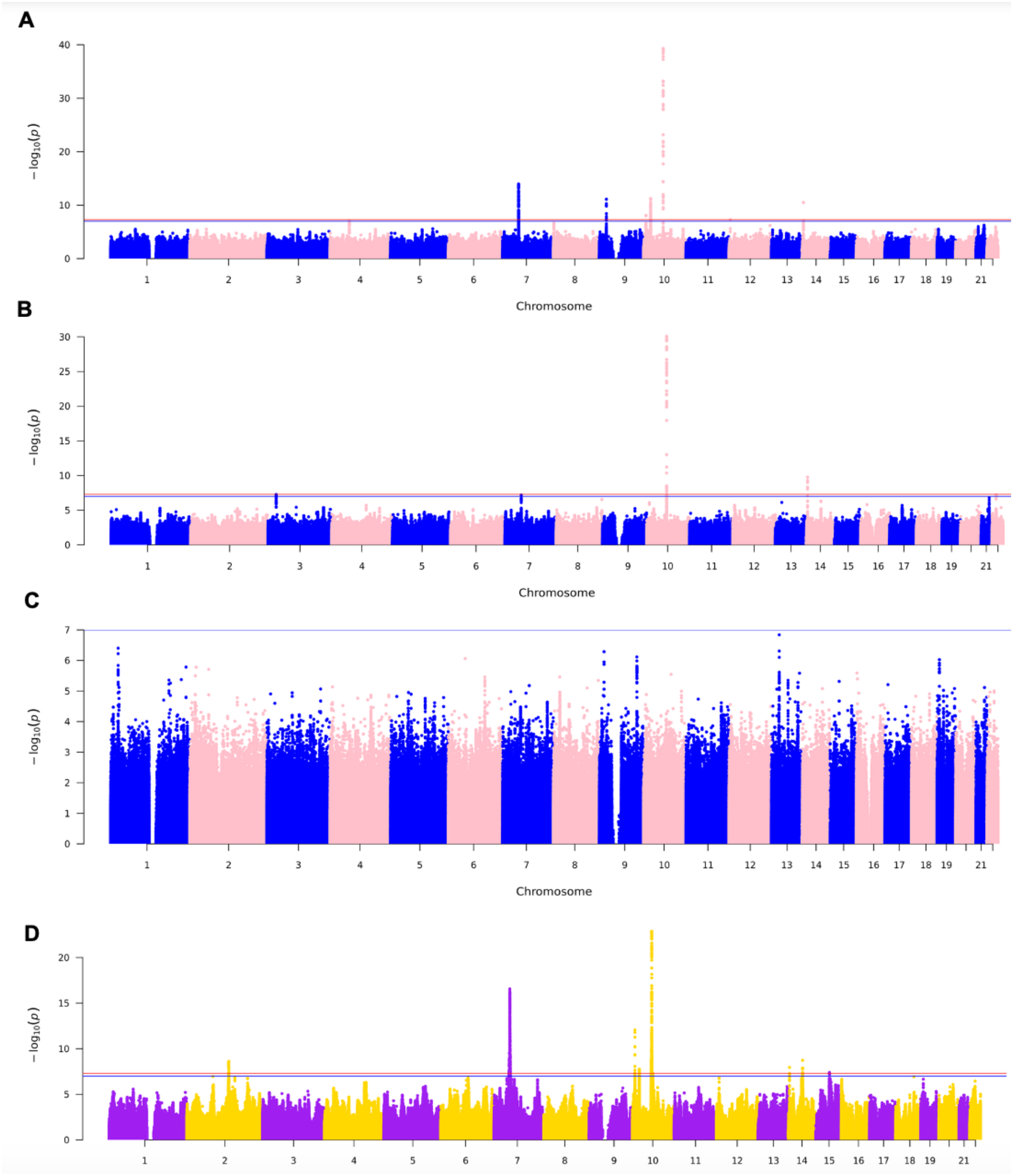
Manhattan plot of the *Tractor* Analysis deconvoluted into Indigenous American-like (A), European-like (B) and African-like (B) ancestry specific summary statistics and the IUT (D). The blue line indicates a suggestive significance of 1 x 10^-7^; the red line indicates genome wide significance 5 x 10^-8^. All loci that were suggestively significant were included in the subsequent fine mapping analysis. Manhattan plots were generated using the *qqman* package ^80^ in R v.4.5.1 ^28^.

**Figure 2:**
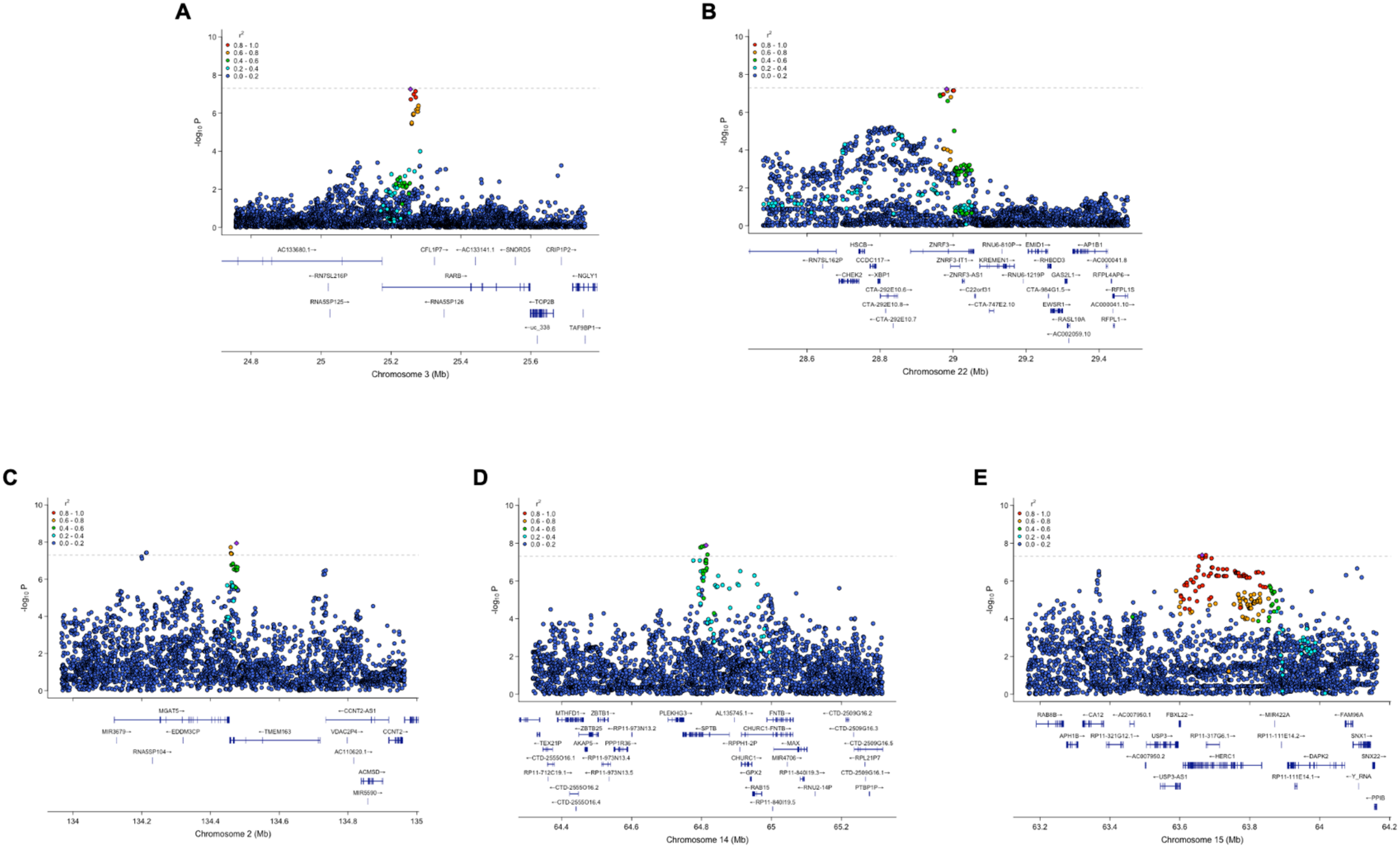
LocusZoom plots ^81^ of regions implicated by ancestry-aware GWAS. The following loci were implicated by Tractor: (A) chr3q24.2 and (B) chr22q12.1.The following loci were implicated by the IUT: (C) chr2q21.3, (D) chr14q23.3, and (E) chr15q22.2.

**Table 1:** Results of Tractor and IUT Discovery Analysis. The odds ratios (OR), 95% confidence intervals, and p-values corresponding to the putatively novel variants are given. Effect size across (*β*) IA-, EUR-, and AFR-like ancestries, as well as the Cochran’s Heterogeneity Test Statistic (*χ*^2^) and heterogeneity p-values (P_het_), are listed.

| **Chr** | **Pos** | **SNP** | **Locus** | **Risk** | **Ref** | **OR** | **L95** | **U95** | **P<sub>Disc</sub>** | ***β<sub>IA</sub>*** | ***β<sub>EUR</sub>*** | ***β<sub>AFR</sub>*** | ***χ<sup>2</sup><sub>Het</sub>*** | **P<sub>Het</sub>** |
|---|---|---|---|---|---|---|---|---|---|---|---|---|---|---|
| 3 | 25255638 | rs149940080 | chr3q24.2 | GA | G | 1.92 | 1.52 | 2.42 | 5.51 x 10<sup>-8</sup> | 0.651 | 0.030 | 0.309 | 15.291 | 4.78 x 10<sup>-4</sup> |
| 22 | 28978734 | rs35145983 | chr22q12.1 | C | CA | 1.32 | 1.19 | 1.46 | 5.71 x 10<sup>-8</sup> | 0.276 | -0.002 | -0.078 | 19.108 | 7.09 x 10<sup>-5</sup> |
| 2 | 134465926 | rs2289471 | chr2q21.3 | C | A | 1.18 | 1.07 | 1.32 | 2.48 x 10<sup>-9</sup> | 0.273 | 0.124 | -0.120 | 4.607 | 9.99 x 10<sup>-2</sup> |
| 14 | 64816857 | rs3216700 | chr14q23.3 | CT | C | 1.22 | 1.10 | 1.35 | 1.89 x 10<sup>-9</sup> | 0.380 | 0.065 | 0.070 | 8.57 | 1.38 x 10<sup>-1</sup> |
| 15 | 63664147 | rs142929421 | chr15q22.2 | T | C | 1.54 | 1.21 | 1.97 | 4.05 x 10<sup>-8</sup> | 0.342 | 0.443 | 0.073 | 0.279 | 0.87 |

**Table 2:** P-values of fine-mapped or index* SNPs across known and putatively novel loci. The variants reported are either the lead SNP from each credible set or, if no credible sets were nominated, the index variant from each analysis type. For loci implicated by Tractor, odds ratios and p-values were derived from the ancestry-specific Tractor analysis from which the variant was identified. For loci implicated by IUT, odds ratios were obtained from the Latino GWAS meta-analysis and p-values were from the IUT.

| Chr | Pos | Variant | Locus | Test | Risk | Ref | OR | L95 | U95 | P<sub>LAT</sub> |
|---|---|---|---|---|---|---|---|---|---|---|
| 2 | 60599667 | rs2665658* | 2p16.1 | Known | A | C | 1.06 | 1.00 | 1.13 | 5.73 x 10<sup>-2</sup> |
| 2 | 134465926 | rs2289471* | 2q21.3 | IUT | A | C | 1.18 | 1.07 | 1.32 | 2.48 x 10<sup>-9</sup> |
| 2 | 145366886 | rs17481869* | 2q22.3 | Known | A | C | 1.12 | 0.97 | 1.30 | 1.36 x 10<sup>-1</sup> |
| 3 | 25255643 | rs200058514 | 3q24.2 | Tractor | A | G | 1.92 | 1.52 | 2.42 | 5.51 x 10<sup>-8</sup> |
| 5 | 132691304 | rs1859139 | 5q31.1 | Known | C | T | 1.24 | 1.14 | 1.35 | 3.92 x 10<sup>-7</sup> |
| 6 | 33579153 | rs210143 | 6p21.31 | Known | C | T | 1.17 | 1.09 | 1.25 | 5.72 x 10<sup>-6</sup> |
| 6 | 135090090 | rs9376090 | 6q23 | Known | T | C | 1.09 | 1.00 | 1.19 | 5.41x 10<sup>-2</sup> |
| 7 | 50409989 | rs17133807 | 7p12.2 | Known | A | G | 1.29 | 1.21 | 1.38 | 6.31 x 10<sup>-15</sup> |
| 7 | 50314031 | rs7791218 | 7p12.2 | Known | A | G | 1.29 | 1.22 | 1.38 | 2.39 x 10<sup>-16</sup> |
| 7 | 50369910 | rs77147528 | 7p12.2 | Known | G | A | 1.26 | 1.16 | 1.37 | 3.02 x 10<sup>-8</sup> |
| 7 | 50108779 | rs1911761 | 7p12.2 | Known | A | C | 1.33 | 1.14 | 1.55 | 2.86 x 10<sup>-4</sup> |
| 7 | 50212855 | rs56377625 | 7p12.2 | Known | T | A | 1.31 | 1.20 | 1.43 | 1.10 x 10<sup>-9</sup> |
| 8 | 129142000 | rs72730213 | 8q24.21 | Known | A | G | 1.23 | 1.12 | 1.35 | 8.56 x 10<sup>-6</sup> |
| 9 | 21993965 | rs2811711 | 9p21.3 | Known | T | C | 1.32 | 1.19 | 1.47 | 3.23 x 10<sup>-7</sup> |
| 9 | 21966528 | rs56018935 | 9p21.3 | Known | G | C | 1.36 | 1.22 | 1.51 | 2.55 x 10<sup>-8</sup> |
| 9 | 22049657 | rs10811645 | 9p21.3 | Known | G | A | 1.24 | 1.16 | 1.32 | 2.86 x 10<sup>-10</sup> |
| 9 | 21636523 | rs10081720 | 9p21.3 | Known | A | C | 1.17 | 0.98 | 1.40 | 7.69 x 10<sup>-2</sup> |
| 9 | 81132456 | rs76925697* | 9q21.31 | Known | A | T | 1.31 | 1.08 | 1.59 | 5.68 x 10<sup>-3</sup> |
| 10 | 8062245 | rs3824662 | 10p14 | Known | A | C | 1.29 | 1.22 | 1.37 | 2.90 x 10<sup>-16</sup> |
| 10 | 22146912 | rs4397732 | 10p12.31/10p12.2 | Known | A | G | 1.23 | 1.14 | 1.32 | 3.29 x 10<sup>-8</sup> |
| 10 | 22538345 | rs11013045 | 10p12.31/10p12.2 | Known | G | T | 1.28 | 1.20 | 1.38 | 6.09 x 10<sup>-12</sup> |
| 10 | 61679392 | rs10821906 | 10q21.2 | Known | C | T | 1.02 | 0.96 | 1.08 | 5.01 x 10<sup>-1</sup> |
| 10 | 61961417 | rs7090445 | 10q21.2 | Known | C | T | 1.74 | 1.64 | 1.85 | 1.59 x 10-<sup>72</sup> |
| 10 | 63329679 | rs7092504 | 10q21.3 | Known | A | G | 1.13 | 1.06 | 1.20 | 3.21 x 10<sup>-4</sup> |
| 10 | 68569307 | rs10998283* | 10q21.3 | Known | A | G | 1.15 | 1.06 | 1.24 | 5.22 x 10<sup>-4</sup> |
| 10 | 124604169 | rs12779515 | 10q26.13 | Known | C | T | 1.15 | 1.09 | 1.22 | 2.93 x 10<sup>-6</sup> |
| 12 | 96251827 | rs78405390 | 12q23.1 | Known | C | A | 1.20 | 1.07 | 1.35 | 1.59 x 10<sup>-3</sup> |
| 14 | 23119522 | rs2239635 | 14q11.2 | Known | G | C | 1.34 | 1.26 | 1.42 | 9.55 x 10<sup>-22</sup> |
| 14 | 64816857 | rs3216700* | 14q23.3 | IUT | C | CT | 1.22 | 1.10 | 1.35 | 1.89 x 10<sup>-9</sup> |
| 15 | 63664147 | rs142929421* | 15q22.2 | IUT | A | G | 1.21 | 1.06 | 1.39 | 2.01 x 10<sup>-7</sup> |
| 17 | 39423130 | rs145835664 | 17q21.1 | Known | A | G | 1.20 | 1.04 | 1.39 | 1.43 x 10<sup>-2</sup> |
| 17 | 39829548 | rs3816470 | 17q21.1 | Known | A | G | 1.15 | 1.08 | 1.22 | 7.69 x 10<sup>-6</sup> |
| 17 | 49458411 | rs62077744 | 17q21.32 | Known | T | C | 1.18 | 1.06 | 1.32 | 3.94 x 10<sup>-3</sup> |
| 21 | 38429817 | rs11088430 | 21q22.2 | Known | G | T | 1.24 | 1.15 | 1.34 | 2.38 x 10<sup>-8</sup> |
| 21 | 38412830 | rs55681902 | 21q22.2 | Known | C | T | 1.24 | 1.17 | 1.32 | 7.05 x 10<sup>-12</sup> |
| 22 | 28978734 | rs35145983* | 22q12.1 | Tractor | A | CA | 1.32 | 1.19 | 1.46 | 5.71 x 10<sup>-8</sup> |

As there were no additional available Latino ALL cohorts available, we sought to replicate the 5 potentially novel signals from *Tractor* and the IUT in a multi-ethnic context, although we recognize the limitation of cross-ancestry replication ^49^ – particularly given that our findings are likely to be enriched for alleles with lower effect sizes or frequencies in other populations. To account for varying linkage disequilibrium (LD) patterns across populations, we tested all variants with a P < 1 x 10^-7^ at the putatively novel risk loci in a cohort comprised of self-identified non Latino Black, East Asian, and White-individuals (Total N = 1588 cases and 64186 controls; **Supplementary Table 4**). After correction for multiple testing (P_replication_ = 0.05/5 loci = 0.01), we found evidence of replication at chr3q24.2, (rs149940080 and rs200058514, P = 9.45 – 9.68 x 10^-3^; **Supplementary Table 4**), and evidence near nominal significance at chr14q23.3 (rs17102113, P = 1.07 x 10^-2^). In our study, the index variant at chr14q23.3 (rs3216700), is not replicable in the multi-ethnic dataset. However, it is in moderate LD with rs17102113 in admixed American populations (R^2^ = 0.494), but very weakly correlated in Non-Finnish European populations (R^2^ = 0.003), potentially explaining the pattern of replication signal ^50^. While the chr14q23.3 region has been suggestively implicated in a previous ALL GWAS ^51^, the chr3q24.2 locus does not appear to have been previously identified by computational studies.

### Pinpointing the set of likely causal variants by multi-population fine-mapping

Statistical fine-mapping at the variant level is necessary to nominate likely causal variants among tagging variants by LD. As Latinos are an admixed population, we first compared multi-ancestry and multi-ethnic fine-mapping approaches using SuShiE^31^ in summary statistics mode (**Supplementary Figure 1**). In multi-ancestry fine-mapping, the genomes of Latino individuals were first deconvoluted into two or three ancestry components (IA-like, EUR-like, and/or AFR-like ancestries). Ancestry-specific summary statistics and ancestry-specific LD were used for fine-mapping. For multi-ethnic fine-mapping, we used summary statistics corresponding to GWAS conducted in each self-reported race/ethnicity strata (e.g. Latino, Non-Latino White, etc). We fine-mapped known and putatively novel loci with at least one variant with *P <* 1x10^-7^ from our ancestry-aware GWAS meta-analyses.

We evaluated multi-ancestry fine-mapping using either Latino (MA_LAT_) cohorts only or combining Latinos and Non-Latino White (MA_LAT+NLW_) cohorts, for increased sample size. MA_LAT_ and MA_LAT+NLW_ behaved comparably. Both methods nominated a similar number of credible sets (CS) when considering only IA-like and EUR-like ancestry tracts (2.69 and 2.84 CS per locus for MA_LAT_ and MA_LAT+NLW_, respectively), or when considering IA-like, EUR-like, and AFR-like ancestries (3.33 and 3.13 CS per locus for MA_LAT_ and MA_LAT+NLW_, respectively; **Supplementary Table 5**). Credible set size of MA_LAT+NLW_ was larger than that of MA_LAT_, with an average of 6.64 variants per CS compared to 4.94, potentially reflecting the greater sample size for GWAS or the heterogeneous nature of LD when the Non-Latino White cohort was included.

When comparing multi-ancestry fine-mapping (MA_LAT+NLW_) to multi-ethnic fine-mapping using Latino and Non-Latino white cohorts of the same sample size (ME_LAT+NLW_), ME_LAT+NLW_ fine-mapping nominated fewer credible sets (1.67 CS per locus vs. 3.13 CS per locus) and more variants per CS (18.67 vs. 6.63). Notably, the MA_LAT+NLW_ strategy using Latino and Non-Latino White datasets was able to nominate credible sets for 4 of the 5 loci identified in this study with ancestry aware methods, while its ME counterpart nominated 0 (**Supplementary Table 5**). This might suggest that multi-ancestry fine-mapping is more suitable for nominating credible sets at loci identified through ancestry-aware or admixed GWAS. Further, multi-ancestry fine-mapping appears to be more efficacious, producing more numerous and more precise CSs (**Supplementary Figure 5**). However, in MA_LAT+NLW_, we observed instances of multiple single SNP credible sets with high PIPs across certain established risk loci, such as *IKZF1*, and more credible sets nominated than expected (**Supplementary Table 6-7**). As fine-mapping methods were not designed to utilize ancestry-deconvoluted summary statistics, we elected to apply multi-ethnic fine-mapping across the largest multi-ethnic ALL datasets to which we have access, including African Americans and East Asian cohorts from CCRLP/Kaiser-GERA^20,21^, to inform downstream analysis including identification of potential causal genes. In combined four-population multi-ethnic fine-mapping, the credible sets nominated at 12 out of 27 total known loci analyzed (chr6p22.3, chr7p12.2, chr8q24.21, chr9p21.3, chr10p14, chr10p12.13, chr10p12.2, chr10q21.1, chr10q21.3, chr10q26.13, chr17q21.1, and chr21q22.2) contained the exact risk SNPs previously implicated by GWAS^1^ (de Smith et al, 2024). Though 4 population multi-ethnic fine-mapping did not nominate credible sets for other potentially novel loci, 1 credible set was detected for the chr3q24.2 locus – consistent with its replication in the multi-ethnic GWAS. Credible sets and posterior inclusion probabilities of each index SNPs (**Supplementary Table 8**) were then used for downstream analysis to implicate causal genes.

### Implicating the causal genes for ALL

In order to prioritize putatively causal genes relevant to the etiology of ALL, including at established risk loci and at the putatively novel locus chr3q24.2, we employed a variety of variant-to-gene linking strategies. To determine whether ALL risk loci may influence disease susceptibility through regulating gene expression in immune cells, we performed colocalization analysis^47^ of fine-mapped known and novel ALL risk variants and sc-eQTLs from peripheral blood mononuclear cells (PBMCs)^45^. Evidence of colocalization was expressed as the posterior probability of the variants influencing both ALL case-control status and gene expression in immune cells. We further cross-referenced our list of variants with an ensemble SNP-to-gene map (cS2G), which combines evidence from eQTLs and putative enhancer-gene links to produce a score weighted by strategy confidence^39^. Finally, we also identified the nearest protein coding gene to each fine-mapped variant, which has been shown to be reasonable strategy with high recall ^52^. Consistencies across these three strategies and their respective metrics served as suggestive evidence for implicating a gene as causal for ALL (**Figure 3, Supplementary Table 9)**. Generally, concordance between the gene linking strategies was low to moderate. With the exception of chr6p22.3 and chr7p12.2, the sc-eQTL method appears to primarily disagree with the genes nominated by the nearest gene and cS2G strategies. Of loci with nominated credible sets, the nearest gene and cS2G strategies were the most concordant, with the methods implicating the same gene 61.5% of the time. Nearest gene and sc-eQTL colocalization had a concordance rate of 52.9% and cS2G and sc-eQTL colocalization nominated the same gene 28.6% of the time. Regardless, as expected, known ALL risk genes such as *IKFZ1*, *ARID5B*, *PIP4K2A*, *GATA3*, *CDKN2A/CDKN2B*, *CEBPE*, and *BAK1* are moderately to strongly nominated across all three strategies **(Figure 3**). Suggestive support is also shown for *IKZF3,* with strong evidence from nearest gene but a low cS2G score. The nominated genes broadly have roles in B-cell development, apoptosis, tumor progression, or immune response. The putatively novel locus on chromosome 3q24.2 is mapped to *RARB* by nearest gene and weakly linked to *TOP2B* via sc-eQTL. *RARB* and *TOP2B* have been previously uncovered as driver mutations in acute promyelocytic ^53^ and lymphoblastic leukemia ^54^, respectively.

**Figure 3:**
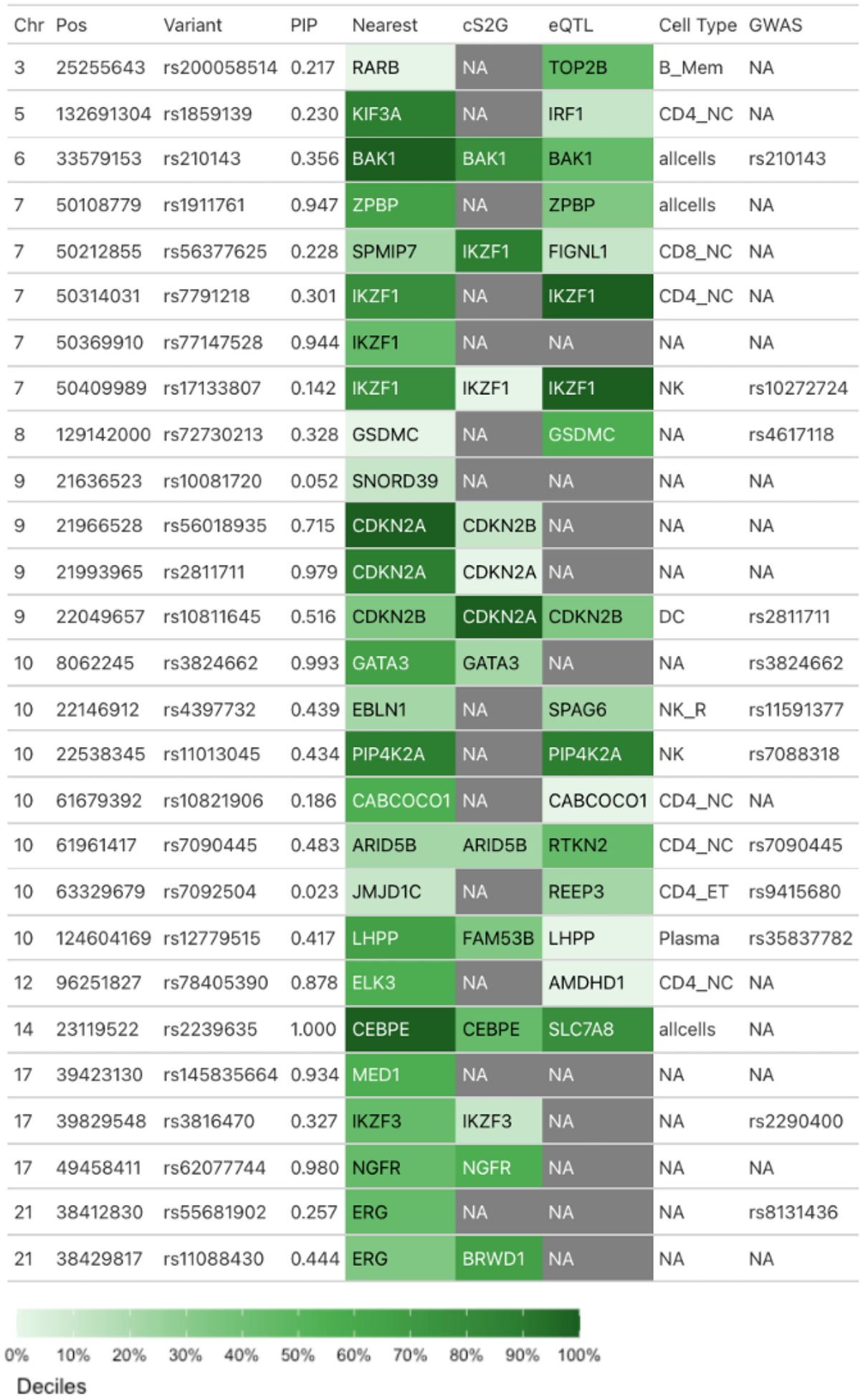
Highlighted results of the SNP-to-gene mapping analysis. Strength of evidence using nearest gene (metric: distance), combined SNP-to-gene (score), and sc-eQTL colocalization (posterior probability) were arranged in deciles; the nominated genes were colored accordingly. If a credible set contains a SNP previously nominated by GWAS^1^, it is noted in the GWAS column.

## Discussion

As there is strong prior evidence that IA-like ancestry, found predominantly among Latinos today, may confer excess risk to ALL either through higher frequency of the risk allele or larger effect sizes, we applied and evaluated ancestry-aware methods *Tractor* ^15^ and an ancestry-genotype *IUT* ^17^ to multiple cohorts of self-reported Latino individuals to further elucidate the genetic architecture of ALL. We found that the IUT and Tractor could complement standard methods. Despite our evaluation focusing on GWAS-identified variants, the *IUT* showed higher statistical power at 12 of 27 previously known loci and *Tractor* displayed improved performance at loci suggestively enriched for GxLA. Applying these ancestry-aware methods genome-wide, we uncovered putatively novel ALL risk loci (chr2q21.3, chr3p24.2, chr14q23.3, chr15q22.31, and chr22q12.1), two of which we were able to replicate in external multi-ethnic cohorts, suggesting that further loci are likely to be found with increasing sample sizes.

Interestingly, the lead variants at putatively novel loci from the *Tractor* analysis (chr3p24.2 and chr22q12.1) show significant effect size heterogeneity by local ancestry (**Table 1**). As effect sizes of causal variants tend to be consistent across ancestries, it is possible that the observed heterogeneity may be induced by interaction with other causal genes on the same ancestral background or environmental factors that correlate with ancestry ^7,16^. In the context of ALL, gene-gene interaction has not been extensively examined. A previous in-vitro study ^55^ suggested interaction between *ARID5B* and *IKZF1*, but synergy between nearby ALL risk variants – those likely on the same ancestral haplotype – has not been experimentally or computationally investigated. Synergy between environmental variables and known ALL risk alleles, however, has been previously documented ^56–58^, with variants interacting with maternal folic acid intake or insecticide use ^56,58^, paternal smoking habits ^56^, and notably, proxies of early childhood exposure to infectious agents ^58^. Though the prior studies did investigate environmental variables relevant to the immune-based and overall etiology of ALL ^59^, these analyses were limited to *IKZF1* and/or *ARID5B* variants, leaving the possibility of undiscovered GxE interaction across known and novel ALL loci. In light of the prospect of gene-gene or gene-environment interaction, our findings motivate further research into the modulating effects of environmental factors on ALL risk alleles, the joint effects of neighboring risk variants, and whether genetic or non-genetic factors are responsible for the apparent GxLA.

Statistical fine-mapping is a typical post-GWAS analysis performed to identify the likely causal variants within each locus. An under-explored question when performing multi-population fine-mapping, particularly involving an admixed population such as Latinos, is whether fine-mapping should be performed stratified by genetic ancestry (such as IA-, European-, and African-like ancestry), or by ethnicity (such as Latinos, Black Americans, East Asians). The former requires local ancestry deconvolution, which has its own errors and intricacies, but can confer a power boost over multi-ethnic fine-mapping in some instances ^32^. The latter is often how epidemiological cohorts are collected and analyzed, and arguably better in respect to the self-identity of individuals across populations or better reflect common environmental exposures ^60^ (e.g. experiences of structural racism). We thus performed to our knowledge the first benchmarking of fine-mapping using these two approaches involving a 3-way admixed population. We found that, on average, multi-ancestry fine-mapping nominated more credible sets and less variants per credible set compared to the multi-ethnic strategy. Based on literature metrics ^61^, the reduced credible set size of multi-ancestry fine mapping might suggest that this method outperforms multi-ethnic strategies in identifying causal signals across the cross-ancestry allele frequency spectrum. However, we had some reservations with multi-ancestry fine-mapping as currently implemented in our admixed population. Specifically, we observed numerous single-SNP credible sets with PIP > 0.98, often as the 3^rd^, 4^th^, or 5^th^ credible sets of the locus (**Supplementary Table 6-7**). The *IKFZ1* locus is an example of this, where a previous study of a Latino cohort based on conditional analysis with individual level genotypes identified 3 causal signals ^5^, whereas our current multi-ethnic fine-mapping analysis (ME_LAT+NLW_) nominated 5 CSs and MA_LAT+NLW_ nominated 7 (**Supplementary Table 5**). This pattern can also be seen across the known loci, at which the number of credible sets for MA_LAT+NLW_ multi-ancestry fine-mapping ranged from 1 to 9, while that of multi-ethnic fine-mapping, using all cohorts, ranged from 1 to 5. It has not been established that many ALL-associated loci harbor multiple independent causal variants and as the power to detect allelic heterogeneity should increase with sample size ^62^, our multi-ancestry analysis is unlikely to be powerful enough to detect so many causal variants per locus. Further, variants with high PIP in these CSs were often not genome-wide or even suggestively significant in the Tractor analysis, suggesting some instability of the local ancestry LD matrix or form of LD mismatch ^32^ may be responsible for these results, despite the use of in-sample LD. This motivated our decision to use multi-ethnic fine-mapping results for downstream in-silico functional analysis, though we submit this work as a starting point for multi-ancestry fine-mapping in admixed populations with more than two source populations.

Using the credible sets nominated by all available multi-ethnic fine-mapping data, we identified plausible causal genes for ALL using three approaches: nearest gene, an ensemble cS2G score, and colocalization with sc-eQTLs from immune cells. Our analysis affirmed previous findings regarding established ALL risk genes and identified additional ones for consideration. Given the immune-related etiology of ALL, it is expected that the genes with the strongest evidence of involvement (same gene nominated across strategies) are involved in B-cell development (*IKZF1* and *ARID5B*), apoptosis (*BAK1*), and tumor suppression (*CDNK2A*). These associations are established within the literature ^1^. However, at chr7p12.2, a locus presumed to mainly be associated with *IKZF1*, our strategies nominated additional genes. At this locus, the lead SNP from fine mapping, rs56377625, mapped to *IKZF1* (combined SNP to gene), *FIGNL1* (eQTL), and *SPMIP7* (nearest gene). Another SNP within the same locus, rs1911761, was associated with *ZPBP* by the nearest gene and eQTL-colocalization strategies. *FIGNL1*, a gene linked to *IKZF1* within the literature, is involved in double-strand break repair, with cells deficient in the gene showing impaired homologous recombination repair ^63^. Previous studies have found that *IKZF1* risk alleles decrease expression of *FIGNL1* in Epstein-Barr transformed B-cells ^64^ or have been generally identified as eQTLs for *FIGNL1*^65^. Support for a potential link between *ZPBP* and *SPMIP7* and leukemogenesis is sparse, as both genes have functions related to fertility and spermiogenesis, although associations between fertility-based disease and risk for ALL have been previously identified ^66^. Nonetheless, based on the available literature and our findings, it appears that *IKZF1* variants directly, and possibly indirectly through modulation of *FIGNL1* expression in cytotoxic lymphocytes, impact ALL risk.

At the putatively novel chr3p24.2 locus, which replicated in our multi-ethnic study, our SNP-to-gene analysis linked regional variant rs200058514 to two biologically plausible genes, *RARB* and *TOP2B*. *RARB*, the nearest protein-coding gene to the variant, is a retinoic acid receptor and has been found to be involved in cell growth, differentiation, and embryonic morphogenesis ^67^. Previous studies have identified *RARB* fusion genes in individuals with acute myeloid and promyelocytic leukemia ^67–69^, as well as methylation of the gene in high hyperdiploid ALL B-cell ALL cases ^70^. Though weakly nominated by our sc-eQTL data from B memory cells, *TOP2B*, has been directly implicated in acute lymphoblastic leukemogenesis and B-cell development. Liu et al. (2025) described a novel *TOP2B:AFF2* fusion gene in a B-cell ALL patient that impacted regulation of early B-cell differentiation markers, including *PAX5* ^54^. Further, *TOP2B*-deficient mice display B-cell defects and reduced *PAX5* expression ^71^. The nomination of *TOP2B* follows the pattern of GWAS implicated variants occurring at the sites of known somatic drivers of ALL^59^. Given the support from case studies, mouse models, and confirmatory results from our analysis, these data highlight the potential roles of both *RARB* and *TOP2B* in ALL risk, and future research could focus on their exact mechanism in the etiology of the disease.

The index variant for the other Tractor-identified putatively novel locus in the chr22q12.1 region, rs35145983, was nearest to protein coding gene *ZNRF3* and colocalized with a sc-eQTL for the gene *XBP1* in CD4 T lymphocytes. *ZNRF3*, though not directly implicated in ALL etiology, is a regulator of the Wnt/*β*-catenin pathway; deregulation of this pathway can result in aberrant hematopoiesis ^72^. *XBP1* is associated with unfolded protein response, which works to resolve stress in the endoplasmic reticulum ^73^ and is involved in host protection during activated immune response ^74^. A previous study implicated *XBP1* in malignant cell growth, with loss of the gene in murine *RAS* Mutated pre-B ALL cells leading to apoptosis, modulated through the abrogation of IL-7 signaling ^75^. Another study similarly found that *XBP1* inhibition triggered apoptosis of pre-B ALL cells and lengthened survival times of recipient transplant mice ^76^. Despite the chr22q12.1 region not replicating in our multi-ethnic validation dataset, *ZNRF3* and *XBP1* could represent two viable candidate genes, with the latter showing promise as a potential therapeutic target for ALL^75^.

The primary limitations of this study pertain to model comparison, ancestry-mismatched sc-eQTL data and a lack of cell type diversity for colocalization analysis. Though we compared standard GWAS, *Tractor*, and the *IUT*, we acknowledge that each method tests varying null hypotheses. The different null hypotheses may impact interpretation of the results. It is plausible that the poor performance of Tractor at certain loci might not be indicative of low GxLA, but of high ancestry enrichment – a condition in which Tractor has been observed to lose power due to its null hypothesis that there is only a local ancestry effect^7^. However, in our case, there does appear to be a pattern of GxLA at known ALL loci in which Tractor outperforms standard GWAS, supporting our current interpretation. Regarding colocalization, the sc-eQTL data from the OneK1K dataset was derived from individuals of European ancestry, rather than from Latino individuals. This may not substantially impact the interpretability of our findings, because even though predictability of gene expression is tightly linked to having ancestry matched training data (Mogil et al., 2018), a recent study of lymphoblastoids ^77^ found that effect sizes and direction of effect of eQTLs tend to be similar across human populations ^77,78^. Perhaps more importantly, our sc-eQTL data lacked various cell types relevant to leukemia etiology, namely pre- and pro-B cells that are earlier precursors to the naive and memory B cells we analyzed in this study. Indeed, only the posterior probabilities for colocalization at known loci (7p12.2 and 10q21.3) exceeded the literature threshold of 0.8 ^79^; among the potentially novel loci, only chr22q12.1, linked to *XBP1*, had a marginally suggestive posterior probability (PP = 0.55). Consequently, interpretation of our sc-eQTL results may be limited to mature B-cells and may not reflect cell types relevant to early-stage leukemogenesis.

The analytical framework we undertook in this study investigated the genetic architecture of ALL, identified potentially novel risk loci, and implicated various putatively causal risk genes. Our findings support the current known etiology of ALL, with many of the nominated genes having a role in B-cell development and the immune system, and identify further avenues for exploration. To our knowledge, no other previous GWAS has directly implicated possible therapeutic target *XBP1* or driver mutation *TOP2B* in risk of developing ALL, though in vivo and in vitro studies have provided support for these genes. Overall, this work exemplifies the benefit of including diverse samples in medical genomics studies and leveraging non-traditional methods in GWAS to identify risk loci relevant to all communities.

## Acknowledgments

We would like to thank the families and patients who participated in each study. Data used in this study were generated with support from multiple grants from the National Institutes of Health (R01CA155461, R01CA175737, R01ES009137, P42ES004705, P50ES018172, P42ES0470518, R24ES028524, P20CA262733, U24ES028524, and R01CA262263), the Environmental Protection Agency (RD83615901), the Cancer Prevention and Research Institute of Texas (RP160771, RP210064), and St. Baldrick’s Foundation (consortium grant 522277 with support from the Micaela’s Army Foundation). Analysis performed in this study was supported by F31CA278359 to J.L., R01CA262263 to A.J.d.S., and R35GM142783 to C.W.K.C. A.J.d.S. is a Scholar of Blood Cancer United. The content and conclusions from this work do not reflect the official views of the sponsors. The collection of cancer incidence data used in this study was supported by the California Department of Public Health pursuant to California Health and Safety Code Section 103885; Centers for Disease Control and Prevention’s (CDC) National Program of Cancer Registries, under cooperative agreement 1NU58DP007156; the National Cancer Institute’s Surveillance, Epidemiology and End Results Program under contract HHSN261201800032I awarded to the University of California, San Francisco, contract HHSN261201800015I awarded to the University of Southern California, and contract HHSN261201800009I awarded to the Public Health Institute. The ideas and opinions expressed herein are those of the authors and do not reflect the opinions of the State of California, Department of Public Health, the National Cancer Institute, and the Centers for Disease Control and Prevention or their Contractors and Subcontractors. The biospecimens and/or data used in this study were obtained from the California Biobank Program (CBP request #26 and #1380) Section 6555(b), 17 CCR). The California Department of Public Health is not responsible for the results or conclusions drawn by the authors of this publication. Computation of this work was supported by USC’s Center for Advanced Research Computing (https://www.carc.usc.edu/).

